# Cardiometabolic Changes During a 5- to 6-Day Residential Whole-Food, Plant-Based Program: A Retrospective Pre-Post Analysis of 8 Cohorts

**DOI:** 10.64898/2026.12.11.26370255

**Authors:** David M. Goldman, Brian Asbill, Brandon Huynh, Laurie Kortowich, Elizabeth Winings, Jane Esselstyn, Adam Sud, Sachin A. Shah

## Abstract

**Background:** Residential plant-based programs report rapid cardiometabolic changes, but few analyses address missing data, high-density lipoprotein cholesterol (HDL-C), or regression to the mean.

**Methods:** This retrospective pre-post analysis used records from 8 cohorts (2015-2019) of a 5- to 6-day residential whole-food, plant-based program. Fasting lipids, glucose, blood pressure, and weight were measured the morning after arrival and on the final morning. Observed pairs were analyzed, with multiple imputation and cohort-clustered mixed models as sensitivity analyses.

**Results:** Of 648 attendees, 632 were included (66.7% women; mean age, 51.4 years). Low-density lipoprotein cholesterol decreased by 11.8% (95% CI, 10.7-12.9), non-HDL cholesterol by 12.3%, HDL-C by 9.6%, triglycerides by 16.8%, systolic blood pressure by 9.5 mmHg (95% CI, 8.4-10.5), and weight by 1.2 kg (all P < .001). The total cholesterol to HDL-C ratio showed little change. Decreases occurred in all 8 cohorts and exceeded the changes expected from regression to the mean.

**Conclusions:** Attendance at the 5- to 6-day residential whole-food, plant-based program was associated with decreases in all measured outcomes. Baseline measurements taken shortly after arrival and unrecorded medication changes limit causal inference.

**Implications for Lifestyle Medicine Practice:**

- LDL-C and non-HDL-C decreased by approximately 12%, triglycerides by approximately 17%, and systolic blood pressure by approximately 9 mmHg within approximately 4 to 5 days of an ad libitum whole-food, plant-based diet in a residential setting.
- HDL-C decreased in proportion to total cholesterol, so the total cholesterol to HDL-C ratio changed little; clinicians can anticipate this decrease and interpret it alongside non-HDL-C.
- The number of women below the low-HDL-C threshold of 50 mg/dL increased from 111 to 179, so metabolic syndrome criteria based on HDL-C can misclassify people who adopt a low-fat plant-based diet.
- Blood pressure measured the morning after travel probably overstates the dietary response, and patients taking antihypertensive or glucose-lowering drugs need medication review and monitoring during intensive programs.
- A short residential program may provide an initiation phase for dietary change, but durable benefit depends on follow-up support that has yet to be evaluated.

## Introduction

Cardiometabolic diseases, including ischemic heart disease, type 2 diabetes, and obesity, are leading causes of death and disability worldwide, and cardiovascular disease alone accounted for almost 18 million deaths in 2019.^1^ The American Heart Association’s 2021 Dietary Guidance to Improve Cardiovascular Health identifies the overall dietary pattern as a foundation of cardiovascular prevention.^2^ Prospective cohort studies associate healthful plant-based dietary patterns with a lower risk of coronary heart disease,^3^ and a pooled analysis of 5 prospective studies reported 24% lower ischemic heart disease mortality among vegetarians compared with nonvegetarians.^4^ Meta-analyses of randomized controlled trials show that vegetarian and vegan diets lower low-density lipoprotein cholesterol (LDL-C), total cholesterol, and apolipoprotein B^5,6^ and lower blood pressure,^7,8^ although most of these trials lasted several weeks to several years.

Residential programs allow the early response to a plant-based diet to be observed while all meals are provided. The Pritikin program reported 23% decreases in total cholesterol and LDL-C among 4587 adults over 3 weeks, with most of the LDL-C change occurring in the first 2 weeks.^9^ The 30-day Complete Health Improvement Program (CHIP) reported a 13.0% decrease in LDL-C among 5046 participants, together with an 8.7% decrease in high-density lipoprotein cholesterol (HDL-C).^10^ The McDougall Program reported median decreases of 22 mg/dL in total cholesterol and 8 mmHg in systolic blood pressure (SBP) among 1615 participants after 7 days of an ad libitum low-fat vegan diet.^11^ These programs differed from the program evaluated here in duration, exercise prescription, setting, and medication management. Longer interventions, such as the Lifestyle Heart Trial and the BROAD study, combined diet change with sustained support over months to years.^12,13^ A systematic review of residential retreats reported health improvements but concluded that methodological limitations precluded firm conclusions.^14^ Three methodological questions limit the interpretation of short residential studies. The first concerns the lipid profile as a whole: HDL-C typically decreases on low-fat plant-based diets, so the net atherogenic change is better described by non-high-density lipoprotein cholesterol (non-HDL-C) and the ratio of total cholesterol to HDL-C than by LDL-C alone.^10,15^ The second concerns regression to the mean, which can produce apparent improvement in any single-group analysis of change, particularly in subgroups defined by high baseline values.^16,17^ The third concerns blood pressure measured shortly after travel, as a change of residence can provoke a transitory stress response and first readings tend to exceed later readings.^18,19^

The retreat evaluated here is a 5- to 6-day residential program that provides ad libitum whole-food, plant-based (WFPB) meals to adults with and without cardiometabolic risk factors, including employees who attend through worksite wellness benefits. The present analysis describes the early response in this mixed population and was not designed to evaluate treatment of established disease. The analysis had 3 aims: to estimate changes in fasting lipids, fasting glucose, blood pressure, and body weight with transparent handling of missing data and LDL-C estimation; to characterize the lipoprotein response, including non-HDL-C and sex-specific HDL-C; and to determine whether changes within baseline risk categories exceeded the changes expected from regression to the mean.

## Methods

### Study Design and Reporting

This was a retrospective, single-group, pre-post analysis of de-identified records collected during routine operation of a residential lifestyle program. Reporting follows the Transparent Reporting of Evaluations with Nonrandomized Designs (TREND) statement,^20^ and the intervention is described with reference to the Template for Intervention Description and Replication (TIDieR) checklist.^21^ The completed TREND checklist is provided in Supplemental Table S5. No outcome was registered as primary before the data were analyzed, so the analysis is exploratory and descriptive.

### Setting and Participants

Eight in-person retreat cohorts were held between May 2015 and October 2019, in May 2015, 2016, May 2017, April 2018, June 2018, October 2018, May 2019, and October 2019. Five cohorts were scheduled for 6 days and 3 for 5 to 6 days. Participants enrolled through self-paid online registration or through employer-sponsored attendance offered as a worksite wellness benefit; program records indicate that the May 2015, 2016, April 2018, and June 2018 cohorts consisted of employer-sponsored attendees. Adults aged 18 years or older were eligible if baseline and final measurements were available for at least 1 outcome, and no other exclusion criteria were applied. Self-directed home programs offered by the same organization during this period used different durations and unsupervised data collection and were not included. Four pairs of records in different cohorts shared a date of birth and sex and may represent repeat attendees; each record was retained. The data predate the COVID-19 pandemic, and the menu principles, daily schedule, and measurement procedures were unchanged across the study period.

### Intervention

The retreat was a residential program centered on WFPB nutrition. Participants were offered 3 buffet-style meals at scheduled times each day and served themselves ad libitum, with full choice of foods and no restriction on quantity. Meals excluded added oils, minimized refined sugars, and emphasized minimally processed plant foods. Breakfast included whole-grain cereals and oats, fresh fruit, seeds, plant-based milks, and steamed greens; lunch featured build-your-own bowls and open-faced sandwich bars based on legumes, whole grains, potatoes, and vegetables; and dinner consisted of plant-based entrées, soups, salads, and fresh fruit. Beverages were water, herbal teas, and coffee at breakfast. No salt was added during food preparation, although salt shakers were available at the tables. Food intake was not recorded, and menu records were not retained for each event, so the energy and nutrient composition of the meals, including sodium, could not be quantified.

Participants also attended clinician lectures, nutrition education sessions, cooking demonstrations, and group behavioral counseling, and could join optional daily activities that included gentle yoga, a hike, and resistance-band exercise. Activity sessions were offered daily for 1 hour in the morning before breakfast and for 1 to 2 hours in the afternoon (yoga sessions lasted 1 hour and hikes 2 hours). Medication management remained under the direction of each participant’s own health care provider. The retreat medical directors monitored participants and, when a medication change was needed, contacted the participant’s health care provider to agree on the change and to ensure that follow-up after the retreat was scheduled. The program did not keep individual records of medication changes, which remained the responsibility of each participant’s provider, and the analytic dataset contained no data on adverse events.

### Measurements

Participants arrived on day 1. Baseline measurements were obtained on the morning of day 2, after 1 evening meal at the retreat, and final measurements were obtained on the morning of the last day, approximately 4 to 5 days later. Venous blood was collected between 6:00 and 7:00 AM after an overnight fast of approximately 12 hours (dinner completed by 6:30 PM) and analyzed by Clinical Pathology Laboratories (CPL), a commercial laboratory certified under the Clinical Laboratory Improvement Amendments, on Roche cobas c-series clinical chemistry analyzers. Total cholesterol and triglycerides were measured by enzymatic colorimetric methods, HDL-C by a homogeneous enzymatic colorimetric assay, and serum or plasma glucose by the hexokinase method. LDL-C was reported as a calculated value, with direct enzymatic measurement when triglycerides exceeded assay limits. Blood pressure was measured in the fasting state by trained staff after 5 minutes of seated rest, by auscultation with an aneroid sphygmomanometer (Primacare DS-9185-BK) and a stethoscope (3M Littmann Classic III), using an adult or large adult cuff matched to arm size. Weight was measured on a calibrated digital scale with participants in light clothing and without shoes. Height was not recorded, so body mass index could not be calculated. Sex and date of birth were recorded at registration, and age was calculated on July 2 of the program year; date of birth was not available for the May 2015 cohort. Medication use, diagnoses, smoking status, race and ethnicity, and habitual diet were not available in the analytic dataset.

### Data Processing

Program staff compiled the records into a single de-identified spreadsheet. The original analysis replaced a value that was missing or judged implausible at 1 time point with the participant’s value at the other time point, which assigns a change of zero; this replacement affected 3 to 19 participants per outcome (Figure 1). The implausible values were 1 triglyceride concentration above 1000 mg/dL, 1 total cholesterol value judged to be an entry error, and 1 weight above 1000 lb. Single-value imputation understates uncertainty and, in a pre-post design, biases the mean change toward zero,^22^ so the present analysis set every replaced value to missing, used observed pairs for the primary analysis, and used multiple imputation as a sensitivity analysis. One within-retreat weight change exceeding 10% of baseline weight (−47.5 kg) was also set to missing as physiologically implausible.

**Figure 1.**
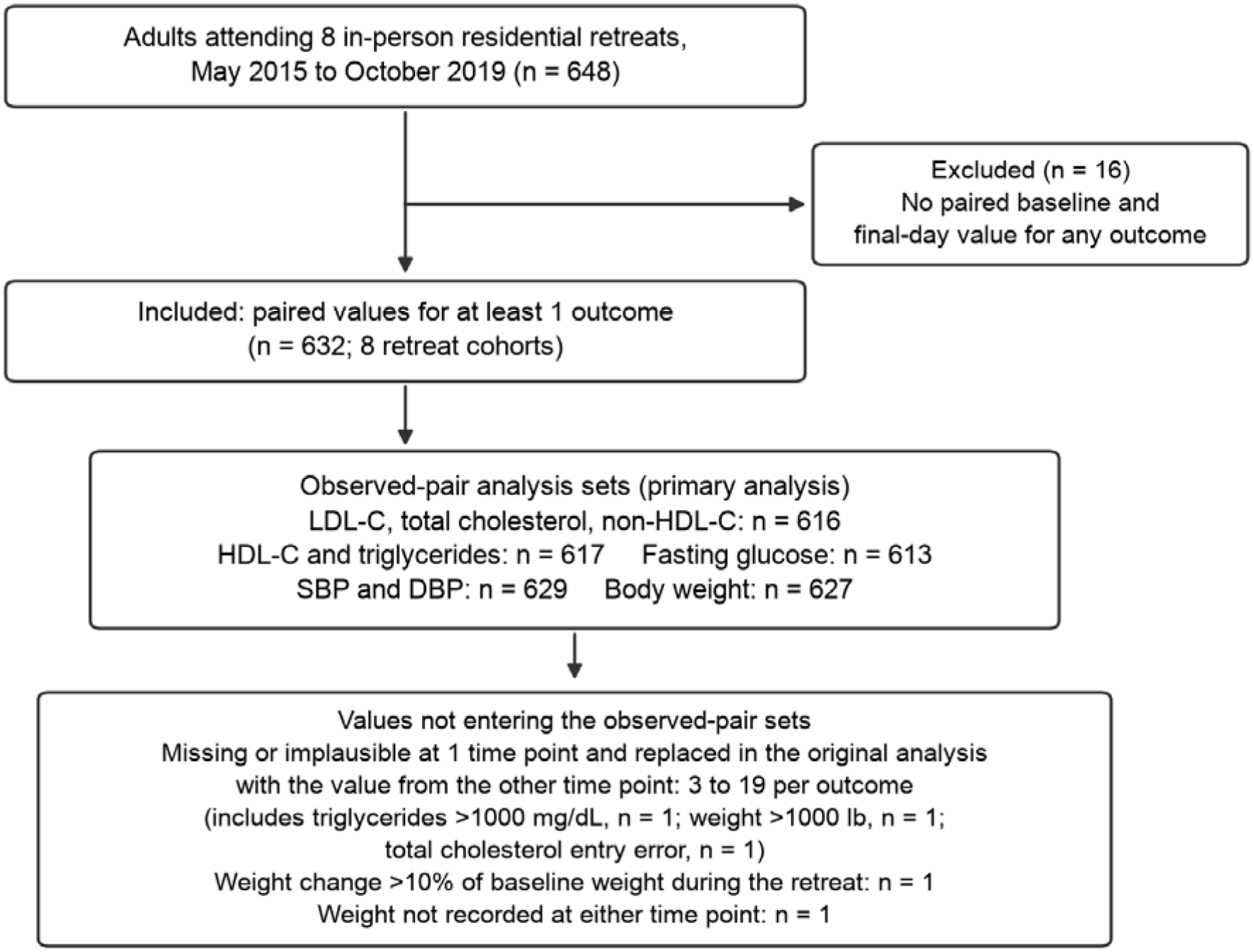
Flow of participants and analysis sets. The original analysis replaced a value missing or implausible at 1 time point with the value from the other time point; the present analysis set these values to missing. DBP indicates diastolic blood pressure; HDL-C, high-density lipoprotein cholesterol; LDL-C, low-density lipoprotein cholesterol; SBP, systolic blood pressure.

The laboratory-reported LDL-C agreed with the Friedewald calculation within 0.5 mg/dL in 618 of 630 baseline samples and 624 of 630 final samples, which is consistent with the laboratory’s practice of reporting calculated LDL-C. Of the 18 discordant values, 6 occurred at triglyceride concentrations above 400 mg/dL, where a directly measured value would be expected. The 2026 American College of Cardiology/American Heart Association dyslipidemia guideline prefers the Martin/Hopkins or Sampson/National Institutes of Health (NIH) equation over both the Friedewald equation and direct measurement.^15^ LDL-C was therefore estimated for every participant at both time points with the Sampson/NIH equation, which retains accuracy at triglyceride concentrations up to 800 mg/dL.^23^ The laboratory-reported values and the Friedewald estimate (restricted to triglycerides ≤400 mg/dL) were analyzed as sensitivity analyses. Non-HDL-C was calculated as total cholesterol minus HDL-C.

### Statistical Analysis

The primary analysis used all observed pairs for each outcome. Values are reported as mean (SD), and the mean within-person change is reported with its 95% CI from the paired t distribution. Percent change is the mean change divided by the baseline mean, and the standardized effect size is the mean change divided by the SD of change. P values for the 8 outcomes reported in the original analysis (LDL-C, total cholesterol, HDL-C, triglycerides, fasting glucose, SBP, diastolic blood pressure [DBP], and weight) were adjusted with the Holm procedure. Triglycerides were also summarized as median (IQR), tested with the Wilcoxon signed-rank test, and analyzed on the log scale as a geometric mean ratio. No sample size calculation was performed, as all eligible attendees were included; with 616 observed pairs and an SD of change of 15.8 mg/dL, the 95% CI half-width for the mean change in LDL-C was approximately 1.2 mg/dL.

Five sensitivity analyses were performed: the original dataset with single-value replacement (n = 632); multiple imputation by chained equations (30 imputations, using all baseline and final values, sex, and program duration as predictors, combined with Rubin rules); linear mixed models of change with a random intercept for cohort, as ignoring clustering underestimates standard errors;^24^ exclusion of changes more than 4 SD from the mean change; and alternative LDL-C estimates. Sex-specific HDL-C was summarized, and the numbers of participants below the conventional low-HDL-C thresholds (<40 mg/dL for men and <50 mg/dL for women) were counted at both time points.

Changes were also summarized within baseline categories of LDL-C (<100, 100-129, 130-159, and ≥160 mg/dL), triglycerides (<150 and ≥150 mg/dL), fasting glucose (<100, 100-125, and ≥126 mg/dL), and SBP (<120, 120-129, 130-139, and ≥140 mmHg). The change expected from regression to the mean within each category was estimated as (r − 1) × (category baseline mean − overall baseline mean), where r is the correlation between baseline and final values, and the corrected change is the observed change minus this expected change.^16,17^ The observed correlation includes true variation in response, so this correction gives an upper-bound estimate of regression to the mean. The contribution of weight loss was examined by regressing each outcome change on weight change with adjustment for centered baseline value; the intercept estimates the change at zero weight change. Differences by sex, program duration, and enrollment route were examined with mixed models that included centered baseline value and a random intercept for cohort. Analyses were performed in Python 3.11.16 with SciPy 1.17.1, pandas 2.3.3, and statsmodels 0.15.0. Tests were 2-sided with α = .05.

### Data Custody and Role of the Program Operator

Engine 2 Immersions, LLC, which operates the retreat, compiled the measurements on an ongoing basis and supplied a de-identified dataset to an independent research team at the University of the Pacific (BH and SAS), which performed data cleaning and the original analysis. DMG repeated the analysis for the present report from the same de-identified dataset. Authors employed by Engine 2 Immersions, LLC, described the intervention and reviewed the manuscript; DMG and SAS had full access to the data and final responsibility for the analysis and its interpretation. The University of the Pacific Institutional Review Board determined that the analysis was exempt from review (see Statements and Declarations).

## Results

### Participants

Of 648 attendees, 632 had paired data for at least 1 outcome and were included (Figure 1). Mean age was 51.4 (SD, 13.8) years (range, 18-83; n = 514), and 417 of 625 participants with recorded sex (66.7%) were women (Table 1). Mean baseline values were near conventional thresholds, but substantial minorities had elevated values: 162 (25.9%) had LDL-C ≥130 mg/dL, 181 (28.9%) had triglycerides ≥150 mg/dL, 54 (8.6%) had fasting glucose ≥126 mg/dL, and 177 (28.1%) had blood pressure ≥140/90 mmHg.

**Table 1.** Baseline Characteristics of Participants (N = 632)

| **Characteristic** | **Value** | **Participants with data, No.** |
|---|---|---|
| Age, y | 51.4 (13.8) | 514 |
| Age range, y | 18-83 | 514 |
| Women, No. (%) | 417 (66.7) | 625 |
| Program scheduled for 6 days, No. (%) | 403 (63.8) | 632 |
| Employer-sponsored cohort, No. (%) | 324 (51.3) | 632 |
| Body weight, kg | 85.6 (23.0) | 630 |
| LDL-C, mg/dL | 110.1 (36.9) | 625 |
| Total cholesterol, mg/dL | 189.1 (42.5) | 625 |
| HDL-C, mg/dL | 55.2 (15.6) | 626 |
| Non-HDL-C, mg/dL | 134.0 (41.5) | 625 |
| Triglycerides, mg/dL | 133.1 (72.7) | 626 |
| Fasting glucose, mg/dL | 102.2 (32.2) | 625 |
| SBP, mmHg | 127.1 (17.3) | 631 |
| DBP, mmHg | 80.6 (10.6) | 631 |
| LDL-C ≥130 mg/dL | 162 (25.9) | 625 |
| LDL-C ≥160 mg/dL | 48 (7.7) | 625 |
| Non-HDL-C ≥160 mg/dL | 147 (23.5) | 625 |
| Triglycerides ≥150 mg/dL | 181 (28.9) | 626 |
| HDL-C <40 mg/dL (men) or <50 mg/dL (women) | 179 (28.9) | 619 |
| Fasting glucose 100-125 mg/dL | 185 (29.6) | 625 |
| Fasting glucose ≥126 mg/dL | 54 (8.6) | 625 |
| Blood pressure ≥130/80 mmHg | 404 (64.0) | 631 |
| Blood pressure ≥140/90 mmHg | 177 (28.1) | 631 |

Values are mean (SD) unless otherwise indicated. LDL-C was estimated with the Sampson/National Institutes of Health equation. Date of birth was unavailable for the May 2015 cohort (n = 93). Enrollment route is based on program records for each cohort.
Abbreviations: DBP, diastolic blood pressure; HDL-C, high-density lipoprotein cholesterol; LDL-C, low-density lipoprotein cholesterol; SBP, systolic blood pressure.
To convert cholesterol to mmol/L, multiply by 0.0259; triglycerides to mmol/L, by 0.0113; glucose to mmol/L, by 0.0555.

### Changes in Cardiometabolic Measures

Every outcome decreased from baseline to the final morning (Table 2). LDL-C decreased by 13.0 mg/dL (95% CI, 11.7-14.2), or 11.8%, and total cholesterol decreased by 21.8 mg/dL (95% CI, 20.4-23.2). Triglycerides decreased by 22.3 mg/dL (95% CI, 18.7-25.8); the median decreased from 117 mg/dL (IQR, 85-158) to 98 mg/dL (IQR, 74-131), and the geometric mean ratio was 0.84 (95% CI, 0.82-0.86). Fasting glucose decreased by 4.0 mg/dL (95% CI, 2.7-5.3), SBP by 9.5 mmHg (95% CI, 8.4-10.5), DBP by 6.0 mmHg (95% CI, 5.4-6.7), and weight by 1.2 kg (95% CI, 1.1-1.3). Holm-adjusted P values were below .001 for all 8 outcomes. Individual changes in lipids and blood pressure were distributed approximately symmetrically around the mean; 85% of participants had a decrease in LDL-C and 77% a decrease in SBP (Figure 2). Median changes were −12.0 mg/dL for LDL-C (IQR, −21.9 to −3.7), −8.0 mmHg for SBP (IQR, −17.0 to −2.0), and −3.0 mg/dL for fasting glucose (IQR, −8.0 to 2.0).

**Figure 2.**
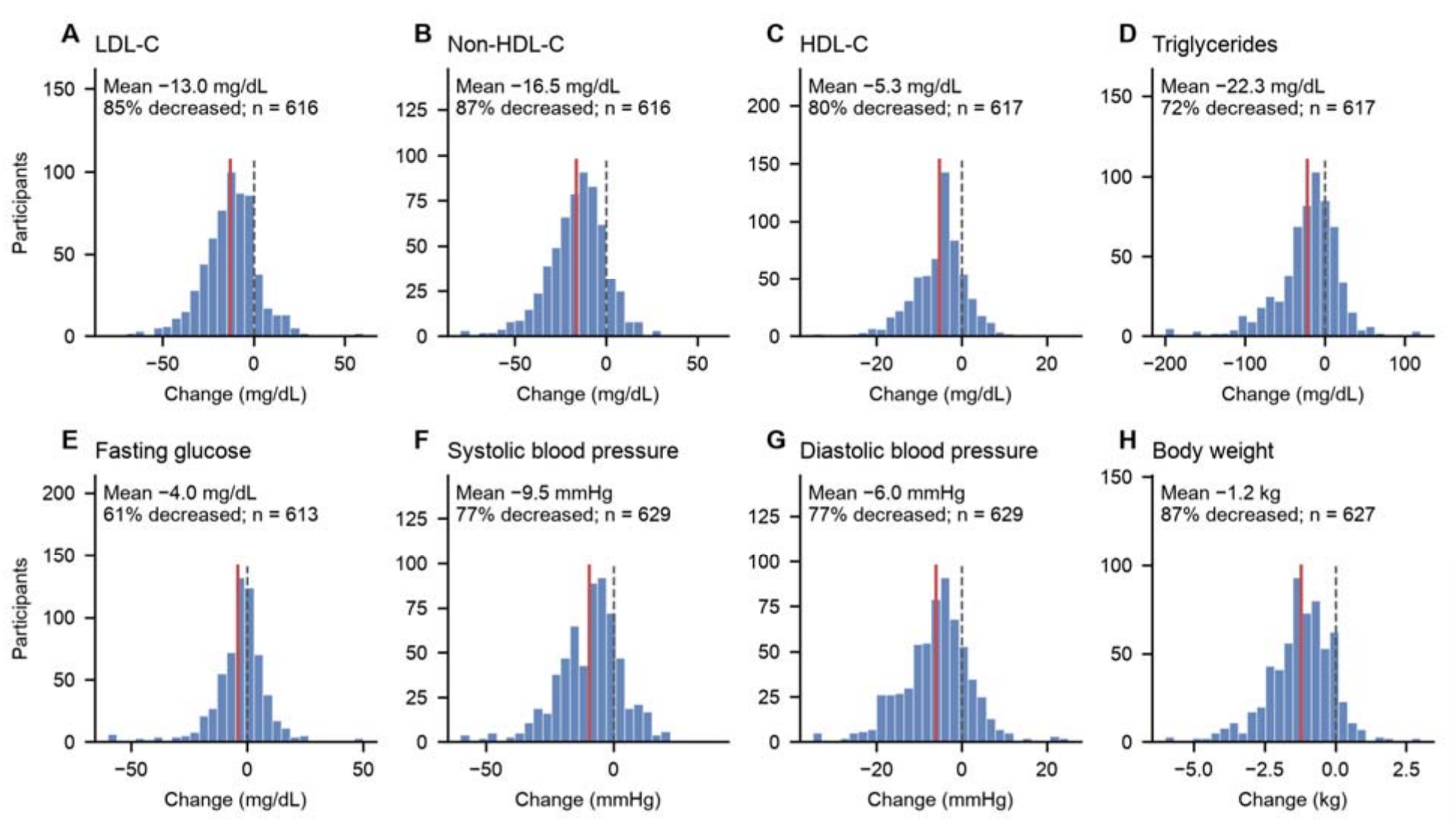
Distribution of within-person changes from baseline to the final morning. Red lines mark the mean change and dashed lines mark zero. Changes beyond the plotted range are shown in the outermost bins (at most 8 participants per panel). LDL-C was estimated with the Sampson/National Institutes of Health equation. Abbreviations as in Figure 1.

**Table 2.** Changes in Cardiometabolic Measures From Baseline to the Final Morning (Observed Pairs)

| **Outcome** | **No.** | **Baseline, mean (SD)** | **Final, mean (SD)** | **Change (95% CI)** | **Change, %** | **Effect size** | **P** |
|---|---|---|---|---|---|---|---|
| LDL-C, mg/dL | 616 | 109.9 (37.0) | 97.0 (35.7) | −13.0 (−14.2 to −11.7) | −11.8 | −0.82 | <.001 |
| Total cholesterol, mg/dL | 616 | 188.9 (42.5) | 167.1 (40.1) | −21.8 (−23.2 to −20.4) | −11.6 | −1.23 | <.001 |
| HDL-C, mg/dL | 617 | 55.3 (15.6) | 49.9 (14.9) | −5.3 (−5.9 to −4.8) | −9.6 | −0.77 | <.001 |
| Non-HDL-C, mg/dL□ | 616 | 133.7 (41.5) | 117.2 (39.1) | −16.5 (−17.8 to −15.2) | −12.3 | −1.00 | <.001 |
| TC/HDL-C ratio□ | 616 | 3.64 (1.20) | 3.58 (1.27) | −0.06 (−0.10 to −0.02) | −1.6 | −0.12 | .004 |
| Triglycerides, mg/dL | 617 | 132.5 (71.8) | 110.2 (54.9) | −22.3 (−25.8 to −18.7) | −16.8 | −0.49 | <.001 |
| Fasting glucose, mg/dL | 613 | 101.8 (32.0) | 97.8 (24.1) | −4.0 (−5.3 to −2.7) | −3.9 | −0.25 | <.001 |
| SBP, mmHg | 629 | 127.1 (17.3) | 117.6 (14.2) | −9.5 (−10.5 to −8.4) | −7.4 | −0.72 | <.001 |
| DBP, mmHg | 629 | 80.6 (10.6) | 74.6 (9.7) | −6.0 (−6.7 to −5.4) | −7.5 | −0.73 | <.001 |
| Body weight, kg | 627 | 85.6 (23.1) | 84.4 (22.5) | −1.2 (−1.3 to −1.1) | −1.4 | −0.99 | <.001 |

Change is the mean within-person change (final minus baseline). Effect size is the mean change divided by the SD of change. P values are Holm-adjusted across the 8 outcomes reported in the original analysis.
□Not included in the Holm adjustment; unadjusted P values are shown.
Abbreviations: DBP, diastolic blood pressure; HDL-C, high-density lipoprotein cholesterol; LDL-C, low-density lipoprotein cholesterol; SBP, systolic blood pressure; TC, total cholesterol.
To convert cholesterol to mmol/L, multiply by 0.0259; triglycerides to mmol/L, by 0.0113; glucose to mmol/L, by 0.0555.

### Lipoprotein Profile and HDL Cholesterol by Sex

Non-HDL-C decreased by 16.5 mg/dL (95% CI, 15.2-17.8), or 12.3%. HDL-C decreased by 9.6%, nearly in proportion to total cholesterol, so the ratio of total cholesterol to HDL-C changed little (3.64 to 3.58; change, −0.06; 95% CI, −0.10 to −0.02). HDL-C decreased by 5.5 mg/dL (95% CI, 4.8-6.2) in women, from 58.8 to 53.3 mg/dL, and by 5.0 mg/dL (95% CI, 4.0-5.9) in men, from 48.3 to 43.4 mg/dL. The number of women with HDL-C below 50 mg/dL increased from 111 to 179 of 408 (78 newly below the threshold and 10 newly above it), and the number of men below 40 mg/dL increased from 62 to 86 of 202. The ratio of total cholesterol to HDL-C was unchanged in women (3.46 to 3.45) and decreased in men (4.00 to 3.84; P < .001).

### Sensitivity Analyses

Estimates were stable across analytic choices (Table 3). The original single-value replacement approach gave slightly smaller changes, as expected from the zero changes it assigns, and multiple imputation gave estimates within 0.3 units of the primary analysis. Mixed models with a random intercept for cohort widened the confidence intervals; the intraclass correlation for change ranged from 0.00 (DBP) to 0.11 (HDL-C). Exclusion of changes more than 4 SD from the mean reduced the glucose decrease from 4.0 to 3.1 mg/dL and left the other estimates essentially unchanged. The laboratory-reported and Friedewald LDL-C estimates differed from the Sampson/NIH estimate by less than 1 mg/dL.

**Table 3.** Sensitivity Analyses for Mean Change From Baseline.

| **Outcome** | **Primary: observed pairs** | **Original single-value replacement (n = 632)** | **Multiple imputation** | **Mixed model with cohort random intercept** | **Excluding changes >4 SD [No. excluded]** |
|---|---|---|---|---|---|
| LDL-C, mg/dL□ | −13.0 (−14.2 to −11.7) | −11.7 (−13.0 to −10.5) | −13.2 (−14.5 to −12.0) | −13.1 (−15.7 to −10.5) | −13.2 (−14.4 to −12.1) [4] |
| Total cholesterol, mg/dL | −21.8 (−23.2 to −20.4) | −21.3 (−22.7 to −19.9) | −22.1 (−23.5 to −20.7) | −22.0 (−26.3 to −17.8) | −21.8 (−23.2 to −20.4) [2] |
| HDL-C, mg/dL | −5.3 (−5.9 to −4.8) | −5.2 (−5.7 to −4.7) | −5.3 (−5.9 to −4.8) | −5.3 (−7.0 to −3.6) | −5.3 (−5.8 to −4.8) [3] |
| Triglycerides, mg/dL | −22.3 (−25.8 to −18.7) | −21.7 (−25.2 to −18.2) | −22.5 (−26.1 to −18.9) | −22.8 (−28.8 to −16.7) | −20.1 (−23.2 to −17.1) [5] |
| Fasting glucose, mg/dL | −4.0 (−5.3 to −2.7) | −3.9 (−5.2 to −2.6) | −4.1 (−5.4 to −2.8) | −4.1 (−6.5 to −1.7) | −3.1 (−4.0 to −2.2) [6] |
| SBP, mmHg | −9.5 (−10.5 to −8.4) | −9.4 (−10.5 to −8.4) | −9.5 (−10.5 to −8.5) | −9.7 (−12.4 to −7.0) | −9.4 (−10.4 to −8.3) [1] |
| DBP, mmHg | −6.0 (−6.7 to −5.4) | −6.0 (−6.6 to −5.3) | −6.0 (−6.7 to −5.4) | −6.0 (−6.8 to −5.3) | −6.0 (−6.6 to −5.3) [3] |
| Body weight, kg | −1.2 (−1.3 to −1.1) | −1.3 (−1.5 to −1.1) | −1.2 (−1.3 to −1.1) | −1.2 (−1.5 to −1.0) | −1.2 (−1.3 to −1.1) [3] |
| LDL-C, laboratory-reported, mg/dL | −12.2 (−13.5 to −11.0) [n = 610] | NA | NA | NA | NA |
| LDL-C, Friedewald, mg/dL□ | −12.4 (−13.6 to −11.1) [n = 609] | NA | NA | NA | NA |

Values are mean change (95% CI). The original single-value replacement analysis replaced a missing or implausible value at 1 time point with the value from the other time point.
□Sampson/National Institutes of Health equation except in the original single-value replacement column, which used laboratory-reported LDL-C with Friedewald substitution when the laboratory value was missing or differed by ≥10 mg/dL.
□Restricted to triglycerides ≤400 mg/dL at both time points.
Abbreviations: DBP, diastolic blood pressure; HDL-C, high-density lipoprotein cholesterol; LDL-C, low-density lipoprotein cholesterol; NA, not applicable; SBP, systolic blood pressure.

### Baseline Categories and Regression to the Mean

Decreases were generally larger in higher baseline categories (Table 4). After correction for the expected regression to the mean, LDL-C decreased by 10.8 to 16.4 mg/dL across categories, triglycerides by 34.8 mg/dL among participants with baseline values ≥150 mg/dL, and SBP by 12.4 mmHg among participants with baseline SBP ≥140 mmHg. The observed SBP decrease of 2.2 mmHg among participants with baseline SBP below 120 mmHg became 8.3 mmHg after correction, so regression to the mean did not account for the decrease in blood pressure in any category. Fasting glucose changed little in participants with baseline values below 100 mg/dL (−0.4 mg/dL) and decreased by 27.8 mg/dL among the 50 participants with baseline values ≥126 mg/dL (17.5 mg/dL after correction).

**Table 4.** Changes Within Baseline Categories and Correction for Regression to the Mean.

| **Outcome and baseline category** | **No.** | **Baseline mean** | **Observed change (95% CI)** | **Expected change from regression to the mean** | **Corrected change** |
|---|---|---|---|---|---|
| **LDL-C, mg/dL (r = 0.91)** |  |  |  |  |  |
| <100 | 257 | 77.6 | −7.8 (−9.3 to −6.2) | 3.0 | −10.8 |
| 100-129 | 200 | 114.6 | −14.7 (−16.5 to −12.8) | −0.4 | −14.2 |
| 130-159 | 112 | 142.9 | −19.5 (−22.5 to −16.5) | −3.1 | −16.4 |
| ≥160 | 47 | 188.4 | −18.9 (−27.1 to −10.7) | −7.4 | −11.5 |
| **Triglycerides, mg/dL (r = 0.78)** |  |  |  |  |  |
| <150 | 440 | 98.8 | −9.7 (−12.1 to −7.3) | 7.5 | −17.2 |
| ≥150 | 177 | 216.1 | −53.4 (−63.0 to −43.9) | −18.6 | −34.8 |
| **Fasting glucose, mg/dL (r = 0.87)** |  |  |  |  |  |
| <100 | 381 | 89.0 | −0.4 (−1.3 to 0.4) | 1.7 | −2.1 |
| 100-125 | 182 | 107.5 | −5.0 (−6.7 to −3.3) | −0.8 | −4.2 |
| ≥126 | 50 | 179.3 | −27.8 (−39.2 to −16.4) | −10.3 | −17.5 |
| **SBP, mmHg (r = 0.66)** |  |  |  |  |  |
| <120 | 198 | 109.0 | −2.2 (−3.6 to −0.7) | 6.1 | −8.3 |
| 120-129 | 164 | 123.6 | −7.7 (−9.3 to −6.1) | 1.2 | −8.9 |
| 130-139 | 128 | 133.3 | −10.9 (−12.7 to −9.2) | −2.1 | −8.9 |
| ≥140 | 139 | 151.3 | −20.6 (−23.0 to −18.1) | −8.1 | −12.4 |

Expected change from regression to the mean = (r − 1) × (category baseline mean − overall baseline mean), where r is the correlation between baseline and final values for the whole cohort. Corrected change = observed change − expected change. The observed correlation includes true variation in response, so the correction is an upper-bound estimate of regression to the mean. Abbreviations: LDL-C, low-density lipoprotein cholesterol; SBP, systolic blood pressure.

### Cohorts, Subgroups, and Weight Change

LDL-C decreased in each of the 8 cohorts, by 9.2 to 19.6 mg/dL, and SBP decreased in each cohort, by 2.6 to 15.0 mmHg (Figure 3; Supplemental Table S1). The smallest SBP change, in the May 2015 cohort, had a 95% CI that included zero. Changes did not differ by program duration for any outcome (P ≥ .07). The only difference by enrollment route was a larger decrease in triglycerides in employer-sponsored cohorts (difference, −9.3 mg/dL; P = .03), which would not remain significant after adjustment for multiple comparisons (Supplemental Table S3). Women had smaller decreases than men in total cholesterol (difference, 5.6 mg/dL; P < .001), non-HDL-C, and triglycerides. Individual weight change was not associated with the change in LDL-C, HDL-C, SBP, or fasting glucose, and the estimated changes at zero weight change were −13.9 mg/dL for LDL-C and −10.0 mmHg for SBP (Supplemental Table S2). Each kilogram of weight loss was associated with a 2.8 mg/dL larger decrease in triglycerides (95% CI, 0.5-5.1).

**Figure 3.**
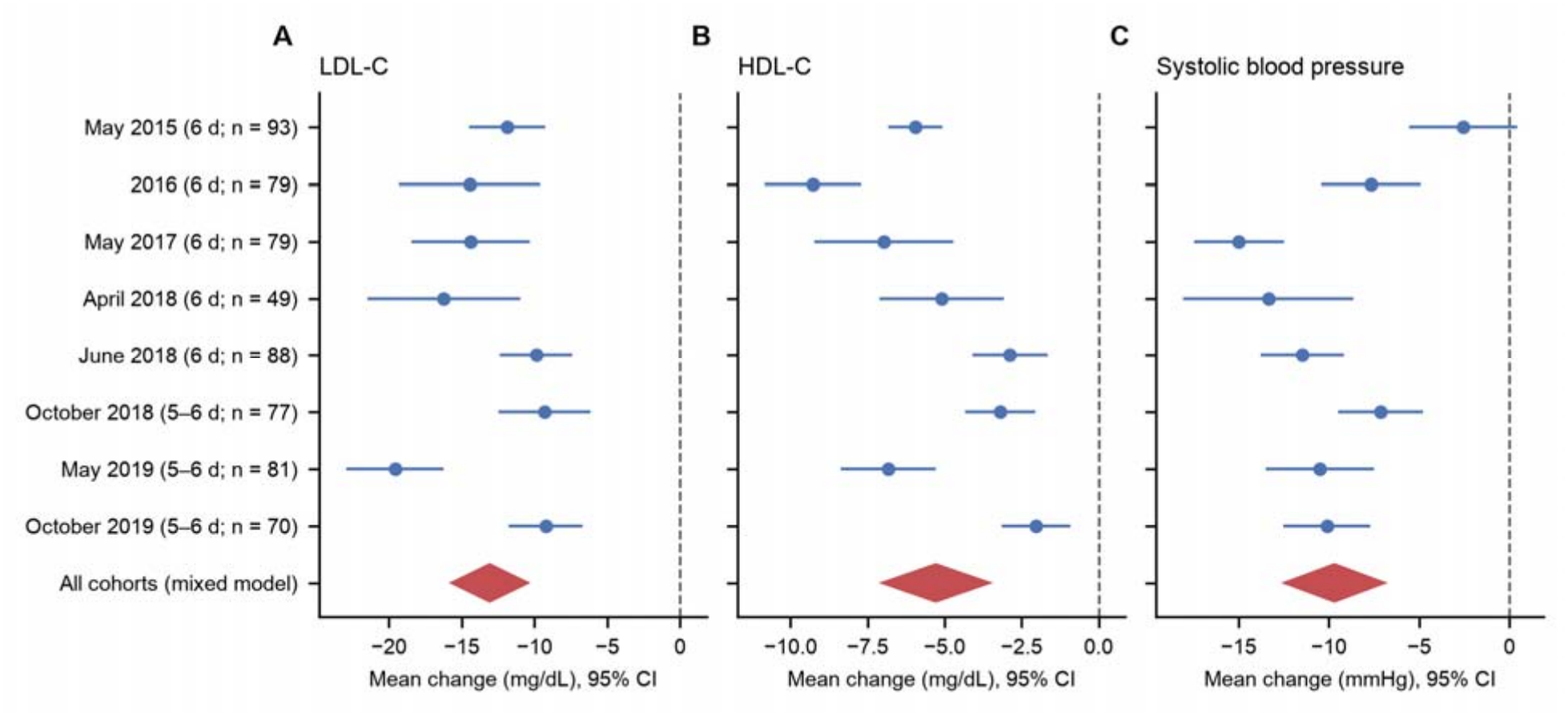
Mean change (95% CI) in LDL-C (A), HDL-C (B), and systolic blood pressure (C) by retreat cohort. Diamonds show the pooled estimate from a mixed model with a random intercept for cohort. Labels give the scheduled duration and the number of participants with paired LDL-C; numbers for HDL-C and systolic blood pressure differ by up to 11 per cohort (Supplemental Table S1). Abbreviations as in Figure 1.

## Discussion

### Principal Findings

Attendance at a 5- to 6-day residential WFPB program was associated with decreases of approximately 12% in LDL-C and non-HDL-C, 17% in triglycerides, and 9.5/6.0 mmHg in blood pressure between measurements obtained approximately 4 to 5 days apart. HDL-C decreased by approximately 10%, so the ratio of total cholesterol to HDL-C was nearly unchanged. The direction of change was consistent across 8 cohorts over 5 years, across approaches to missing data and LDL-C estimation, and within baseline categories after correction for regression to the mean.

### Clinical Significance

The clinical meaning of these changes depends on whether they persist. In meta-analyses of long-term treatment trials, each 1.0-mmol/L (38.7-mg/dL) reduction in LDL-C lowered the risk of major vascular events by approximately 22%,^25^ and each 10-mmHg reduction in SBP lowered the risk of major cardiovascular events by approximately 20%.^26^ If sustained, the observed decrease of 13.0 mg/dL (0.34 mmol/L) in LDL-C would correspond to approximately 8% lower risk of major vascular events, and the observed decrease in SBP would correspond to approximately 19% lower risk of major cardiovascular events. Both projections assume that the changes persist for years and act through the same pathways as drug treatment, and the blood pressure projection is probably an overestimate for the reasons discussed below. The projections therefore indicate the size of benefit that durable dietary change could provide; they do not describe a benefit of the retreat itself. The changes in fasting glucose (4.0 mg/dL) and weight (1.2 kg) are small for most participants, except for the decrease in glucose among participants with baseline values ≥126 mg/dL.

Individual responses should be interpreted cautiously. The average within-person biological coefficient of variation is 6.1% for total cholesterol, 9.5% for LDL-C, 7.4% for HDL-C, and 22.6% for triglycerides,^27^ so a single pair of measurements cannot reliably classify an individual as a responder or nonresponder. The 15% of participants whose LDL-C did not decrease may include true nonresponders and participants whose biological variation masked a response; repeated measurements would be needed to distinguish the two.

### Comparison With Prior Residential Cohorts

The present findings replicate, in an independent program and in a population that included employer-sponsored attendees, the early changes reported in the McDougall, Pritikin, and CHIP cohorts (Table 5).^9–11^ The median decreases of 22 mg/dL in total cholesterol and 8 mmHg in SBP after 7 days in the McDougall cohort are close to the mean decreases of 21.8 mg/dL and 9.5 mmHg observed here,^11^ and a short-term low-fat lacto-vegetarian intervention in 159 volunteers produced decreases of 17.5 mg/dL in total cholesterol, 9.3 mg/dL in LDL-C, and 5.3 mg/dL in HDL-C.^28^ The comparator programs also differed in design: the Pritikin program prescribed daily aerobic exercise, CHIP was delivered in the community without meal provision, and the McDougall Program reduced or stopped many antihypertensive and glucose-lowering medications at baseline, so their effect sizes are not directly comparable with those of a meal-provision retreat of 5 to 6 days. The difference between 4 to 5 days and 7 days of exposure is small, and the present study does not establish a faster response than earlier programs. The contribution of the present analysis lies in replication across 8 cohorts, a uniform LDL-C estimate, reporting of non-HDL-C and sex-specific HDL-C, and correction of category-specific changes for regression to the mean. Triglycerides decreased in the present cohort and in the Pritikin and CHIP cohorts, whereas the overall median was unchanged in the McDougall cohort, whose diet derived approximately 80% of energy from carbohydrate.^11^ The time course of LDL-C agrees with controlled data: plant stanol esters lowered LDL-C by approximately 10% within 8 days, with a plateau by 1 to 2 weeks,^29^ and most of the 3-week LDL-C change in the Pritikin cohort occurred within 2 weeks.^9^ Lower saturated fat and higher viscous fiber intake, the main dietary determinants of LDL-C lowering in controlled trials of the Portfolio dietary pattern,^30^ provide a plausible mechanism, although nutrient intake was not measured here.

**Table 5.** Comparison With Earlier Residential and Intensive Plant-Based Lifestyle Cohorts.

| **Program** | **Setting and duration** | **No.** | **Diet** | **LDL-C** | **HDL-C** | **TC/HDL-C ratio** | **SBP** | **Triglycerides** | **Weight** |
|---|---|---|---|---|---|---|---|---|---|
| Pritikin<sup>9</sup> | Residential; 3 wk; daily aerobic exercise | 4587 | High-complex-carbohydrate, high-fiber, low-fat, low-cholesterol | −23% | −16% | −11% | NR | −33% | NR |
| CHIP<sup>10</sup> | Community program; 30 d | 5046 | Low-fat, plant-based | −13.0% | −8.7% | −3.2% | −5.2% | −7.7% | BMI −3.2% |
| McDougall<sup>11</sup> | Residential; 7 d | 1615 | Low-fat (≤10% of energy) vegan, ad libitum | −16 mg/dL□ | −8 mg/dL□ | NR | −8 mmHg□ | +2 mg/dL□ (P = .34) | −1.4 kg□ |
| Present study | Residential; 5-6 d (4-5 d between measurements) | 632 | WFPB without added oils, ad libitum | −13.0 mg/dL (−11.8%) | −5.3 mg/dL (−9.6%) | −0.06 (−1.6%) | −9.5 mmHg | −22.3 mg/dL (−16.8%) | −1.2 kg |

Values are mean changes unless otherwise indicated; percentages are relative to baseline.
□Median change; LDL-C and HDL-C were available for 1091 and 1092 participants.
Abbreviations: BMI, body mass index; CHIP, Complete Health Improvement Program; HDL-C, high-density lipoprotein cholesterol; LDL-C, low-density lipoprotein cholesterol; NR, not reported; SBP, systolic blood pressure; TC, total cholesterol; WFPB, whole-food, plant-based.

### HDL Cholesterol and the Lipoprotein Profile

The decrease in HDL-C requires a balanced interpretation. HDL-C decreased in proportion to total cholesterol, so the ratio of total cholesterol to HDL-C did not improve in women and improved modestly in men. The CHIP cohort reported a similar pattern, an 8.7% decrease in HDL-C with a 3.2% improvement in the ratio, and 112 participants acquired a metabolic syndrome classification solely through lower HDL-C.^10^ The Pritikin cohort reported a 16% decrease in HDL-C with an 11% decrease in the ratio.^9^ The number of women with HDL-C below 50 mg/dL increased from 111 to 179 in the present cohort, so low-HDL-C criteria, including those used to classify metabolic syndrome, may misclassify people who adopt a low-fat plant-based diet. HDL-C measures the cholesterol content of HDL particles and is an imperfect index of HDL function, and lower HDL-C during plant-based diets may reflect the change in dietary macronutrient composition.^31^ HDL-C also decreases during active weight loss and may recover once weight stabilizes, so the final-morning value may not represent a steady state.^32^ The 12.3% decrease in non-HDL-C, a measure that the 2026 dyslipidemia guideline recommends reporting and prefers over LDL-C when triglycerides are elevated,^15^ indicates a decrease in cholesterol contained in atherogenic lipoproteins. Apolipoprotein B was not measured.

### Blood Pressure

The decreases of 9.5 mmHg in SBP and 6.0 mmHg in DBP exceed the average effects of vegetarian and plant-based diets in longer randomized controlled trials,^7,8^ and features of the measurement protocol probably contributed. Baseline readings were taken on the morning after travel and arrival at an unfamiliar residence, a period associated with a transitory stress reaction,^18^ and initial readings in clinical practice tend to exceed repeat readings taken at the same visit.^19^ Both effects would raise the baseline value for the entire cohort, and neither is removed by correction for regression to the mean within categories. Current recommendations call for repeated readings on a validated device after an adequate rest period;^33^ the present readings were taken by auscultation with an aneroid device, and neither formal validation of the device nor averaging of repeated readings was documented. The heterogeneity among cohorts, from 2.6 mmHg in May 2015 to 15.0 mmHg in May 2017, is consistent with differences in measurement conditions between retreats. The 2 measurements could not describe the trajectory of blood pressure during the retreat, including any acclimatization during the first days, and daily measurements would be needed to separate acclimatization from a dietary effect. Medication changes were coordinated by the retreat medical directors with participants’ own providers but were not recorded in the program records. The McDougall Program reduced or stopped antihypertensive medication at baseline in 86.5% of participants who were taking it,^11^ and similar adjustments at this retreat would confound the observed change. Lower sodium intake may also have contributed, as no salt was added during food preparation and a low-sodium diet lowered SBP within 1 week in a crossover trial,^34^ but salt was available at the tables and sodium intake was not quantified. The observed change in blood pressure should therefore be regarded as an upper estimate of any dietary effect.

### Energy Balance, Weight, and Glucose

The 1.2-kg decrease in weight over 4 to 5 days probably reflects loss of glycogen and associated water more than loss of adipose tissue.^35^ Ad libitum low-fat plant-based diets reduce energy intake; an inpatient crossover trial found intake approximately 689 kcal/day lower on a low-fat plant-based diet than on an animal-based ketogenic diet.^36^ Individual weight change did not explain the lipid or blood pressure changes in the present cohort, but short-term weight change is a poor index of energy balance, so the separate contributions of diet composition and energy deficit cannot be distinguished. Fasting glucose decreased by 4.0 mg/dL, a change of limited clinical significance for most participants, and the decrease was concentrated among the 50 participants with baseline values ≥126 mg/dL. A low-fat vegan diet improved glycemic control in a randomized controlled trial in type 2 diabetes,^37^ but the present data cannot exclude contributions from medication changes, physical activity, or lower energy intake.

### Implications for Clinical Practice

The findings have 4 practical implications for clinicians who refer patients to intensive lifestyle programs. The first is that a measurable response can be expected quickly. Clinicians who obtain a lipid panel before and at the end of a residential program can show patients a decrease in LDL-C and non-HDL-C within the first week, and early weight loss predicted longer-term weight loss in a primary care lifestyle trial.^38^ Whether early biomarker feedback improves adherence after the program has not been tested.

The second implication concerns HDL-C. Patients and clinicians who track HDL-C alone may interpret the decrease as harmful. Counseling before the program can explain that HDL-C usually decreases on low-fat plant-based diets and that non-HDL-C and the ratio of total cholesterol to HDL-C are better summaries of the atherogenic response.^10,15^ The third implication concerns medication safety. Rapid decreases in blood pressure and glucose among people taking antihypertensive, diuretic, insulin, or sulfonylurea therapy can cause hypotension or hypoglycemia, so programs should review medications at arrival, monitor blood pressure and glucose during the stay, and record any dose changes and adverse events.

The fourth implication concerns durability. A residential program removes participants from their usual food environment and reduces the number of food decisions they must make, and habit research suggests that a change in context can disrupt automatic behavior.^39^ An immersive start may therefore provide a useful initiation phase, but this hypothesis was not tested here, because post-retreat dietary intake, habits, and long-term outcomes were not measured. Sustained support can maintain change beyond an intensive start: in the BROAD trial, a non-energy-restricted WFPB diet supported by twice-weekly group meetings for 12 weeks reduced body mass index by 4.4 kg/m² at 6 months and by 4.2 kg/m² at 12 months.^13^ Programs that offer a residential start should be paired with follow-up support, such as meal planning, group visits, or telehealth coaching, and evaluated at 3 to 12 months.

Worksite delivery is also relevant. Employer-sponsored cohorts accounted for 51% of attendees, and changes were similar in employer-sponsored and self-pay cohorts, which suggests that the response is not confined to people who seek out and pay for an intensive program themselves. Employers that offer a residential start as a wellness benefit could therefore reach employees who would not otherwise enroll, although participation rates among eligible employees were unavailable, so reach could not be quantified.

### Strengths and Limitations

The study included 632 adults from 8 cohorts over 5 years and used laboratory measurement of lipids and glucose. The analysis reports observed pairs, a uniform LDL-C estimate, cluster-adjusted estimates, and changes within baseline categories corrected for regression to the mean, which addresses several weaknesses of earlier residential reports.

The single-group design is the principal limitation. Without a concurrent comparison group, the changes cannot be attributed to the meals or to any other component of the retreat, including education, physical activity, sleep, reduced alcohol intake, or relief from work stress. The cohort was not selected on baseline values, so regression to the mean should be small for whole-cohort means, but measurement conditions at arrival could still inflate the baseline blood pressure.

Lipids and glucose were measured once at each time point, and the within-person biological variability of triglycerides is large, so individual changes are imprecise even though cohort means are estimated precisely. Laboratory platforms may have changed over 5 years, but each participant’s paired samples were analyzed within the same week, which limits the effect of any platform change on within-person change. Medication use and changes, diagnoses, body mass index, race and ethnicity, socioeconomic status, food intake, and menu composition were unavailable, and date of birth was missing for 1 cohort. Participant perceptions, satisfaction, and intentions to continue the diet were not collected. Participants chose to attend or were offered attendance by an employer, so the results may not generalize to patients with lower motivation or fewer resources.

Five of the 8 authors are employed by the program operator, which also collected the measurements. The analytic decisions in this report, including the use of observed pairs in place of value replacement and a single LDL-C equation for all participants, were made to reduce potential bias, and the sensitivity analyses show that the direction and approximate size of every change were the same under the original approach. The data were collected between 2015 and 2019, before the COVID-19 pandemic; the dietary approach and the biomarkers measured remain standard in current practice. No outcome was registered as primary, and the results should be regarded as exploratory despite their consistency after Holm adjustment. Finally, no measurements were obtained after the retreat, so the durability of the changes is unknown.

### Future Research

Future studies should include a concurrent comparison group, such as a waitlist or usual-care group; record medications, diagnoses, food intake, and menu composition; measure blood pressure with repeated readings on a validated device after an acclimatization day; measure apolipoprotein B; and follow participants for at least 3 to 12 months to determine whether the changes persist and whether early biomarker feedback improves adherence.

## Conclusions

Attendance at a 5- to 6-day residential whole-food, plant-based program was associated with decreases of approximately 12% in low-density lipoprotein cholesterol and non-high-density lipoprotein cholesterol, approximately 17% in triglycerides, and approximately 9/6 mmHg in blood pressure, with consistent results across 8 cohorts and several analytic approaches. High-density lipoprotein cholesterol decreased in proportion to total cholesterol, so the ratio of the two changed little. The size of the blood pressure change probably reflects measurement conditions at arrival and unrecorded medication adjustments in addition to any dietary effect. Controlled studies with medication records, standardized blood pressure measurement, and follow-up after the retreat are needed to establish the dietary contribution and the durability of these changes.

## Acknowledgments

The authors disclose that Claude (Anthropic) and Grammarly (Grammarly, Inc.) were used for English language editing and to refine the manuscript figures. The authors reviewed, edited, and verified all content and take full responsibility for the manuscript.

## Author Contributions

Conceptualization: LK, SAS. Methodology: SAS, BH, DMG. Data curation: BA, BH, LK. Formal analysis: BH, SAS, DMG. Investigation: BA, LK, EW, JE, AS. Visualization: DMG. Writing – original draft: BH, SAS. Writing – review & editing: all authors. Supervision: SAS. All authors approved the final manuscript.

## Statements and Declarations

## Ethical considerations

The University of the Pacific Institutional Review Board determined that this retrospective analysis of de-identified program records was exempt from review (protocol IRB2026-128; April 20, 2026).

## Consent to participate

The requirement for informed consent was waived by the Institutional Review Board for this retrospective analysis of de-identified records collected during routine program operation.

Participants agreed to health screening at registration and were not enrolled in a research study at the time of attendance.

## Consent for publication

Not applicable.

## Data availability

De-identified data and analytic code are available from the corresponding author on reasonable request, subject to approval by Engine 2 Immersions, LLC.

