## Supplemental Material for "Cardiometabolic Changes During a 5- to 6-Day Residential Whole-Food, Plant-Based Program: A Retrospective Pre-Post Analysis of 8 Cohorts"

**Supplemental Table S1. Baseline Characteristics and Mean Change (95% CI) by Retreat Cohort**

| **Cohort** | **Scheduled duration, d** | **Enrollment** | **No.** | **Age, mean, y** | **Women, %** | **LDL-C, mg/dL** | **Non-HDL-C, mg/dL** | **HDL-C, mg/dL** | **Triglycerides, mg/dL** | **Fasting glucose, mg/dL** | **SBP, mmHg** | **DBP, mmHg** | **Weight, kg** |
| --- | --- | --- | --- | --- | --- | --- | --- | --- | --- | --- | --- | --- | --- |
| May 2015 | 6 | Employer | 93 | NA | 63 | −11.9 (−14.5 to −9.3) [93] | −13.6 (−16.4 to −10.9) [93] | −5.9 (−6.8 to −5.1) [93] | −12.7 (−17.6 to −7.7) [93] | −3.7 (−6.5 to −0.9) [93] | −2.6 (−5.6 to 0.4) [93] | −5.7 (−8.3 to −3.0) [93] | −1.3 (−1.6 to −1.1) [93] |
| 2016 | 6 | Employer | 80 | 46.9 | 64 | −14.4 (−19.3 to −9.6) [79] | −19.7 (−24.8 to −14.7) [79] | −9.3 (−10.8 to −7.7) [79] | −34.5 (−48.6 to −20.4) [79] | −1.8 (−4.7 to 1.1) [79] | −7.7 (−10.4 to −4.9) [80] | −6.8 (−8.4 to −5.1) [80] | −1.5 (−1.7 to −1.2) [80] |
| May 2017 | 6 | Self-pay | 79 | 44.5 | 67 | −14.4 (−18.5 to −10.3) [79] | −17.6 (−22.0 to −13.2) [79] | −7.0 (−9.2 to −4.7) [79] | −20.8 (−31.5 to −10.2) [79] | −7.7 (−13.6 to −1.8) [79] | −15.0 (−17.5 to −12.5) [77] | −7.5 (−9.4 to −5.7) [77] | −1.6 (−1.9 to −1.4) [77] |
| April 2018 | 6 | Employer | 61 | 46.3 | 66 | −16.2 (−21.5 to −11.0) [49] | −22.1 (−26.8 to −17.4) [49] | −5.1 (−7.1 to −3.1) [49] | −35.8 (−50.0 to −21.6) [49] | −9.0 (−15.2 to −2.8) [49] | −13.3 (−18.1 to −8.6) [60] | −7.1 (−9.3 to −4.8) [60] | −1.2 (−1.7 to −0.7) [61] |
| June 2018 | 6 | Employer | 90 | 56.2 | 74 | −9.9 (−12.4 to −7.4) [88] | −12.8 (−15.3 to −10.2) [88] | −2.9 (−4.1 to −1.7) [88] | −18.0 (−25.4 to −10.5) [88] | −4.6 (−7.8 to −1.5) [87] | −11.5 (−13.8 to −9.2) [90] | −5.9 (−7.4 to −4.4) [90] | −0.7 (−0.9 to −0.6) [88] |
| October 2018 | 5–6 | Self-pay | 78 | 58.8 | 73 | −9.3 (−12.5 to −6.2) [77] | −14.4 (−17.8 to −10.9) [77] | −3.2 (−4.3 to −2.0) [78] | −29.9 (−41.5 to −18.3) [78] | 1.1 (−1.2 to 3.4) [78] | −7.2 (−9.5 to −4.8) [78] | −5.0 (−6.6 to −3.3) [78] | −1.2 (−1.4 to −1.0) [78] |
| May 2019 | 5–6 | Self-pay | 81 | 48.7 | 64 | −19.6 (−22.9 to −16.2) [81] | −22.2 (−25.8 to −18.6) [81] | −6.8 (−8.4 to −5.3) [81] | −16.8 (−26.0 to −7.6) [81] | −7.0 (−10.1 to −4.0) [78] | −10.5 (−13.5 to −7.5) [81] | −6.3 (−7.7 to −4.9) [81] | −1.5 (−1.8 to −1.2) [80] |
| October 2019 | 5–6 | Self-pay | 70 | 58.0 | 61 | −9.2 (−11.8 to −6.7) [70] | −12.0 (−14.5 to −9.4) [70] | −2.0 (−3.1 to −0.9) [70] | −16.6 (−26.2 to −7.0) [70] | −0.8 (−3.6 to 1.9) [70] | −10.1 (−12.5 to −7.7) [70] | −4.1 (−5.5 to −2.7) [70] | −0.7 (−0.9 to −0.5) [70] |

Values in brackets are the number of observed pairs. Age was unavailable for the May 2015 cohort. Enrollment route is based on program records.

Abbreviations: DBP, diastolic blood pressure; HDL-C, high-density lipoprotein cholesterol; LDL-C, low-density lipoprotein cholesterol; NA, not applicable; SBP, systolic blood pressure.

**Supplemental Table S2. Association of Within-Retreat Weight Change With Change in Each Outcome**

| **Outcome** | **No.** | **Change in outcome per 1-kg change in weight (95% CI)** | **P** | **Estimated change at zero weight change (95% CI)** |
| --- | --- | --- | --- | --- |
| LDL-C | 611 | −0.75 (−1.74 to 0.25) | .14 | −13.9 (−15.6 to −12.2) |
| Total cholesterol | 611 | 0.15 (−0.95 to 1.25) | .79 | −21.6 (−23.5 to −19.8) |
| HDL-C | 612 | 0.00 (−0.44 to 0.44) | .99 | −5.3 (−6.0 to −4.5) |
| Non-HDL-C | 611 | 0.16 (−0.87 to 1.18) | .76 | −16.3 (−18.1 to −14.6) |
| TC/HDL-C ratio | 611 | 0.03 (−0.01 to 0.06) | .15 | −0.03 (−0.09 to 0.03) |
| Triglycerides | 612 | 2.83 (0.54-5.12) | .02 | −19.2 (−23.1 to −15.4) |
| Fasting glucose | 609 | −0.43 (−1.23 to 0.36) | .29 | −4.7 (−6.0 to −3.3) |
| SBP | 626 | −0.37 (−1.05 to 0.32) | .29 | −10.0 (−11.2 to −8.8) |
| DBP | 626 | −0.19 (−0.66 to 0.28) | .43 | −6.2 (−7.1 to −5.4) |

Linear regression of outcome change on weight change, adjusted for centered baseline value of the outcome. A positive slope indicates a larger decrease in the outcome with greater weight loss.

Abbreviations: DBP, diastolic blood pressure; HDL-C, high-density lipoprotein cholesterol; LDL-C, low-density lipoprotein cholesterol; SBP, systolic blood pressure; TC, total cholesterol.

**Supplemental Table S3. Differences in Mean Change by Sex, Scheduled Duration, and Enrollment Route**

| **Outcome** | **Women minus men (95% CI)** | **6-day minus 5- to 6-day cohorts (95% CI)** | **Employer-sponsored minus self-pay cohorts (95% CI)** |
| --- | --- | --- | --- |
| LDL-C | 2.2 (−0.3 to 4.7); P = .08 | −0.4 (−6.0 to 5.2); P = .89 | 0.4 (−5.1 to 5.9); P = .89 |
| Total cholesterol | 5.6 (2.9-8.2); P = <.001 | −3.0 (−12.0 to 6.0); P = .51 | −1.7 (−10.7 to 7.2); P = .71 |
| HDL-C | 0.8 (−0.3 to 1.9); P = .15 | −2.0 (−5.4 to 1.4); P = .25 | −1.2 (−4.7 to 2.3); P = .50 |
| Non-HDL-C | 4.8 (2.3-7.4); P = <.001 | −0.9 (−7.1 to 5.3); P = .77 | −0.4 (−6.6 to 5.7); P = .89 |
| TC/HDL-C ratio | 0.16 (0.07-0.25); P = <.001 | 0.06 (−0.05 to 0.17); P = .28 | −0.00 (−0.08 to 0.08); P = 1.00 |
| Triglycerides | 9.1 (3.3-14.9); P = .002 | −6.9 (−17.7 to 4.0); P = .22 | −9.3 (−17.6 to −0.9); P = .03 |
| Fasting glucose | 2.1 (0.0-4.1); P = .05 | −2.6 (−5.4 to 0.3); P = .07 | −1.7 (−4.8 to 1.4); P = .28 |
| SBP | −1.2 (−2.9 to 0.6); P = .19 | −0.1 (−4.5 to 4.4); P = .97 | 1.7 (−2.5 to 5.8); P = .43 |
| DBP | −0.2 (−1.4 to 1.0); P = .74 | −0.2 (−2.0 to 1.5); P = .79 | 0.1 (−1.6 to 1.8); P = .89 |
| Body weight | 0.2 (0.0-0.4); P = .04 | −0.1 (−0.5 to 0.3); P = .70 | 0.1 (−0.3 to 0.5); P = .57 |

Linear mixed models of change with a random intercept for cohort. Sex and duration were modeled together with centered baseline value; enrollment route was modeled with centered baseline value. Positive values indicate a smaller decrease in the first-named group. Duration and enrollment route are cohort-level variables estimated from 8 clusters.

Abbreviations: DBP, diastolic blood pressure; HDL-C, high-density lipoprotein cholesterol; LDL-C, low-density lipoprotein cholesterol; SBP, systolic blood pressure; TC, total cholesterol.

**Supplemental Table S4. HDL Cholesterol, the Total Cholesterol to HDL Cholesterol Ratio, and Non-HDL Cholesterol by Sex**

| **Sex** | **No.** | **HDL-C baseline, mean (SD)** | **HDL-C final, mean (SD)** | **HDL-C change (95% CI)** | **Below low-HDL-C threshold, baseline / final, No.** | **Newly below / newly above threshold, No.** | **TC/HDL-C ratio, baseline / final** | **Non-HDL-C change (95% CI)** |
| --- | --- | --- | --- | --- | --- | --- | --- | --- |
| Women | 408 | 58.8 (15.2) | 53.3 (15.1) | −5.5 (−6.2 to −4.8) | 111 / 179 (<50 mg/dL) | 78 / 10 | 3.46 / 3.45 | −14.8 (−16.3 to −13.3) |
| Men | 202 | 48.3 (14.0) | 43.4 (12.0) | −5.0 (−5.9 to −4.0) | 62 / 86 (<40 mg/dL) | 29 / 5 | 4.00 / 3.84 | −19.8 (−22.3 to −17.3) |

Values in mg/dL unless otherwise indicated. Low-HDL-C thresholds were <50 mg/dL for women and <40 mg/dL for men.

Abbreviations: HDL-C, high-density lipoprotein cholesterol; TC, total cholesterol.

**Supplemental Table S5. TREND Checklist**

| **Section** | **Item** | **Descriptor** | **Location in manuscript** |
| --- | --- | --- | --- |
| Title and abstract | 1 | Information on how units were allocated; structured abstract; target population; study design | Title; Abstract (single-group pre-post design, no allocation) |
| Introduction | 2 | Scientific background and rationale; theories used in designing behavioral interventions | Introduction, paragraphs 1-4 |
| Methods: participants | 3 | Eligibility criteria, recruitment method, setting and locations of data collection | Methods: Setting and Participants |
| Methods: interventions | 4 | Details of the interventions for each study condition, including content, delivery, unit of delivery, deliverer, setting, exposure quantity and duration, time span, and activities to increase compliance | Methods: Intervention |
| Methods: objectives | 5 | Specific objectives and hypotheses | Introduction, final paragraph |
| Methods: outcomes | 6 | Clearly defined primary and secondary outcome measures; methods used to collect data; validated instruments | Methods: Measurements; Data Processing (no registered primary outcome) |
| Methods: sample size | 7 | How sample size was determined | Not applicable: all eligible attendees 2015-2019 were included (Methods: Setting and Participants) |
| Methods: assignment method | 8 | Unit of assignment; method used to assign units to study conditions; inclusion of aspects to minimize bias due to nonrandomization | Not applicable: single group; bias addressed with regression-to-the-mean correction and sensitivity analyses |
| Methods: blinding | 9 | Whether participants, those administering the interventions, and those assessing outcomes were blinded | Not blinded (Strengths and Limitations) |
| Methods: unit of analysis | 10 | Description of the smallest unit analyzed; analytic method to account for clustering | Individual participant; mixed models with cohort random intercept (Statistical Analysis) |
| Methods: statistical methods | 11 | Methods to compare groups; methods for additional analyses; methods of imputing missing data; statistical software | Statistical Analysis |
| Results: participant flow | 12 | Flow of participants through each stage; enrollment, assignment, allocation, follow-up, analysis | Figure 1 |
| Results: recruitment | 13 | Dates defining the periods of recruitment and follow-up | Methods: Setting and Participants; Results: Participants |
| Results: baseline data | 14 | Baseline demographic and clinical characteristics | Table 1 |
| Results: baseline equivalence | 15 | Data on study group equivalence at baseline and statistical methods used to control for baseline differences | Not applicable: single group; cohort-level differences in Supplemental Table S1 |
| Results: numbers analyzed | 16 | Number of participants included in each analysis; indication of whether the strategy was intention to treat | Figure 1; Tables 2 and 3 |
| Results: outcomes and estimation | 17 | Summary results for each outcome, with estimated effect size and confidence interval | Table 2; Results |
| Results: ancillary analyses | 18 | Summary of other analyses performed, including subgroup or restricted analyses | Tables 3 and 4; Supplemental Tables S1-S4; Figure 3 |
| Results: adverse events | 19 | Summary of all important adverse events or unintended effects | No adverse event data were in the analytic dataset; medication oversight is described in Methods: Intervention |
| Discussion: interpretation | 20 | Interpretation of results, considering hypotheses, sources of bias, imprecision, multiple comparisons, and limitations | Discussion |
| Discussion: generalizability | 21 | Generalizability of the trial findings, taking into account study population and characteristics of the intervention | Strengths and Limitations |
| Discussion: overall evidence | 22 | General interpretation of the results in the context of current evidence and current theory | Comparison With Prior Residential Cohorts; Table 5 |

TREND indicates Transparent Reporting of Evaluations with Nonrandomized Designs.
